# Untargeted plasma metabolomic profiling of cognitive impairment in an elderly Latino community-based cohort

**DOI:** 10.64898/2026.12.17.26370803

**Authors:** Lisa Blackmer-Raynolds, Yu Yu, Yufan Gong, Yuyuan Lin, Allison E. Aiello, Dean Jones, Beate Ritz, Kimberly C. Paul

## Abstract

**INTRODUCTION:** Latino Americans have a 1.5-fold increased risk of developing dementia compared to non-Hispanic Whites, making them one of the most at-risk demographic groups within the United States. However, they remain underrepresented in dementia research, limiting our ability to identify potential drivers of disease risk within this population. Latino Americans also bear a disproportionate burden of established dementia risk factors including cardiovascular and metabolic diseases. This increased rate of metabolic risk factors suggests that metabolic disease may contribute to cognitive decline in this population, but the specific metabolic pathways involved remain unclear. We hypothesized that untargeted metabolomics would reveal metabolic changes associated with cognitive impairment in elderly Mexican Americans, the largest Latino subgroup in the United States.

**METHODS:** We performed high-throughput, untargeted metabolomics on 952 plasma samples from elderly Mexican Americans enrolled in the Sacremento Latino Study on Aging (SALSA), 141 of which displayed cognitive impairment. Metabolome-wide association analysis (MWAS) was performed adjusting for age and gender with sensitivity analyses to evaluate the effects of additional covariates. We used pathway analysis employing four different approaches to identify metabolic pathways most consistently associated with cognitive status.

**RESULTS:** We identified 45 metabolite features associated with cognitive impairment, including several that have previously been associated with cognitive decline. The metabolic pathways associated with cognitive status included fatty acid metabolism, membrane lipids, carbohydrates, and phenylalanine metabolism.

**DISCUSSION:** Identification of both specific metabolites and metabolic pathways associated with cognitive decline in Latino Americans validates and builds upon previous research results and highlights potential markers or drivers of cognitive impairment.

## 1 BACKGROUND

Metabolic dysfunction has been widely linked to cognitive decline. Patients with diabetes, for example, are at an estimated 1.5-to-2-fold higher risk of developing dementia^1,2^. In recent years, wide scale, targeted and untargeted metabolomic studies have begun to identify a range of metabolic markers in the blood of patients with dementia and cognitive decline. Prospective studies have identified lipids, lipoproteins, and amino acids associated with dementia risk^3^. Some of the most consistent associations are increases in sphingolipids, particularly sphingomyelin, and altered amino acids such as decreased branched-chain amino acids^3,4^. Levels of these metabolites have been shown to change before diagnosis and predict the rate of cognitive decline, likely reflecting some of the pathogenic changes during disease development and potentially even drivers of disease progression^5^.

While these studies provide a great foundation for understanding metabolomic changes associated with cognitive decline, they have primarily been conducted among largely non-Hispanic White, affluent populations and, thus, do not accurately reflect the racial, ethnic and socioeconomic disparities that exist in dementia prevalence. Latino Americans, for instance, have a 1.5-fold greater risk of developing dementia than non-Hispanic Whites, making them one of the highest risk demographic groups within the United States^6^. This elevated risk is thought to be due primarily to socioeconomic factors including lower access to health care and education and higher rates of known risk factors including diabetes and cardiovascular disease^6^. Dementia rates are expected to continue to rise across racial and ethnic groups in the coming decades, but Hispanic Americans, primarily comprised of Mexican Americans, are expected to show the steepest increase in prevalence within the United States, increasing 7-fold over current estimates by 2060^7^. This highlights the need to better understand factors that modulate disease susceptibility specifically within this population.

To address this gap, in the present study we performed an untargeted metabolome-wide association analysis of dementia and cognitive impairment using plasma samples from the Sacramento Area Latino Study on Aging (SALSA), a 10-year prospective study of Mexican Americans living in the Sacramento area^8^. Compared to many dementia studies, SALSA participants on average have relatively low socioeconomic status and education levels and high rates of metabolic disorders^9-11^. Further, because metabolomic profiling was performed on plasma collected across early stages of cognitive decline, including samples obtained prior to any formal diagnosis, this study may provide insight into early metabolic responses or even contributors to cognitive decline in a population disproportionately affected by dementia yet underrepresented in metabolomics research.

## 2 METHODS

### 2.1 Study population

Samples for metabolomic analyses were acquired from the SALSA, a prospective cohort study designed to investigate the prevalence of cognitive decline in older Mexican Americans living in the Sacramento Valley. Details on study design and participant recruitment can be found in previous publications^8,12^. Briefly, 1,789 community-dwelling adults aged 60 years or older were recruited between 1998 and 1999. Eligibility criteria included self-identification as either Latino or Mexican American, proficiency in either English or Spanish, and residence outside of an institutional setting. Seven home visits were performed in 12-to-15-month increments, with additional telephone check-ins to update health and medical information. On average, participants completed five visits over 6.5 years of follow-up with annual attrition rate of approximately 2.6% from mortality and 2.3% from loss of follow-up. Plasma samples were collected during each home visit, along with cognitive, health, and demographic data. The present study utilized a subset of participants and study visits based on plasma sample availability. In total, 811 participants who remained cognitively healthy throughout follow-up and 141 who developed incident cognitive impairment were included. While the metabolomic samples were selected based on availability, the demographic features of participants with and without metabolomic data are very similar, suggesting that there are not clear signs of selection bias (**Supplemental Table S1**).

All participants performed written informed consent at the time of study enrollment, and the study was approved by the institutional review boards of the University of California at San Francisco (UCSF), Los Angeles (UCLA), University of Michigan, and Columbia University.

### 2.2 Cognitive Assessment

Cognitive performance and dementia diagnosis protocols have also been outlined in depth in earlier SALSA pubplications^8^. In brief, cognitive status was evaluated at each study visit using both the Modified Mini Mental State Exam (3MSE)^13^ and the delayed recall trial of the Spanish and English Verbal Learning Test (SEVLT)^14^ adjusting for age and education level. If an individual’s score fell below the 20^th^ percentile on either adjusted test (3MSE < 84 or delayed recall < 7) or they were part of a systematic randomly selected 20% subsample, the participant was referred for formal neuropsychological evaluation. Neuropsychological testing was performed using the Spanish English Neuropsychological Assessment Scales (SENAS)^15^ (adjusted for age, sex, education, and language) and Informant Questionnaire on Cognitive Decline in the Elderly (IQCODE)^16^. Participants were further referred to neurological examination if they met at least one of the following criteria: (1) a score below the 10th percentile on one or more of the six SENAS tests and a score on the IQCODE of 3.40 or greater (2) impaired scores on four or more neuropsychological tests, or (3) IQCODE greater than 4.0. A team of neurologists and a neuropsychologist determined the clinical diagnosis of participants using criteria that required (1) clinically significant impairment, representing decline from premorbid function, in two or more separate cognitive domains and (2) clinically significant impairment of independent functioning. Memory impairment was not required for a diagnosis of dementia in accordance with the Alzheimer’s Disease (AD) Diagnostic and Treatment Center guidelines for vascular dementia diagnosis^17^. Participants identified as having dementia were referred for magnetic resonance imaging (MRI) and appropriate laboratory tests to determine dementia subtype. The present study considered a participant cognitively impaired if they were classified as being either cognitively impaired but not demented (CIND) or as having any form of dementia at any point within the follow-up window. In contrast, a participant was considered cognitively healthy if they did not reach the diagnostic criteria for either CIND or dementia at any point during the follow-up period.

### 2.3 Untargeted High-Resolution Metabolomics

A total of 1,546 (1,331 cognitively normal and 251 cognitively impaired) plasma samples were used for metabolomics with up to three plasma samples per participant from across study visits. Sample processing and analysis was performed at the Clinical Biomarkers Laboratory at Emory University based on previously validated protocols^18^. Briefly, samples were removed from long-term -80°C storage, thawed on ice, and randomly sorted into batches of 40. Plasma samples were extracted by incubating 50 µL of plasma with 100 µL acetonitrile solution containing eight isotopically labeled internal standards ([13C6]-D-glucose, [15N,13C5]-L-methionine, [13C5]-L-glutamic acid, [15N]-L-tyrosine, [3,3-13C2]-cystine, [trimethyl-13C3]-caffeine, [U-13C5, U-15N2]-L-glutamine, [15N]-indole) on ice for 30 minutes prior to centrifugation (10 minutes at 14,000xg at 4°C). The resulting supernatants were immediately transferred to a 4°C autosampler for injection in a predetermined run order. Each batch of 40 samples was run with an additional six samples of a pooled reference plasma (Qstd) for a total of 234 runs and each study contained one NISTSRM-1950 plasma sample run at the beginning and end of the study (National Institutes of Standards and Technology Standard Reference Material-1950) that was used for quality control. Samples were analyzed in triplicate using liquid chromatography and Fourier transform high-resolution mass spectrometry (LC-HRMS, Dionex Ultimate 3000, HF Q-Exactive, Thermo Scientific) with a dual pump configuration to enable parallel analyte separation and column flushing. Samples were analyzed using both hydrophilic interaction liquid chromatography (HILIC; Walters XBridge BEH Amide XP, 2.1 × 50 mm^2^, 2.6 μm particle size) with positive electrospray ionization (ESI+) and reverse phase (endcapped C18, Higgins Targa, 2.1 × 50 mm, 3 µm) chromatography with negative electrospray ionization (ESI-).

#### 2.3.1 Quality Control and Sample Pre-Processing

The coefficient of variation (CV = SD/mean * 100%) and Pearson correlation across triplicates was calculated for each sample and across the Qstd samples. Samples with an average CV across metabolite features of greater than 30% or a Pearson correlation less than 0.9 were re-analyzed. In total, 9,992 features were measured on the C18 column and 10,588 on the HILIC column. Initial analysis of the raw data demonstrated median CV across Qstd samples of 117.35 for HILIC and 98.05 for C18 (**Supplemental Figure S1A-B**). Principal component analysis (PCA) was used to evaluate batch effects, highlighting clear clustering of samples based on batch (**Supplemental Figure S1C-D**). To reduce noise within the results, sparce features observed in less than 25% of samples (166 HILIC and 289 C18 features) were removed prior to normalization and batch correction leaving a total of 10,422 HILIC and 9,703 C18 features. Several pre-processing steps were evaluated including log_2_ transformation, several normalization methods (no normalization, median normalization, and quantile normalization), and batch correction using *ComBat*^19^, to select the pipeline that resulted in the smallest CV across the Qstd (**Supplemental Table S2**). The pipeline with the lowest average CV consisted of log_2_ transformation, median normalization, and *ComBat* batch correction and fell within our pre-established CV threshold of less than 30%. This approach was therefore applied to all samples. After normalization, features were filtered based on the CV of the Qstd. Features with a CV greater than 25% or less than -25% were removed. This included 5,448 HILIC and 4,286 C18 features, leaving a total of 4,974 HILIC and 5,417 C18 features used in the metabolome-wide association study (MWAS).

### 2.4 Statistical Analysis

#### 2.4.1 Metabolome-Wide Association Analysis

MWAS was performed using independent linear regression models for HILIC and C18 estimating the effect of each feature on cognitive status and correcting for gender and age at baseline. The *limma* package^20^ and empirical Bayes (*eBayes*) function was used to obtain log_2_ fold change (LFC) estimates comparing cognitively healthy participants to those with cognitive impairment. Since some participants provided multiple blood samples, the *duplicateCorrelation* function was used to account for repeated measures using a pooled repeated measures design. Multiple testing correction was performed for each model using the Benjamini-Hochberg procedure and features with an adjusted p value less than 0.05 were considered statistically significant. Sensitivity analyses were run to evaluate the effects of batch, education level, birthplace, and diabetes status; however, none were found to have a substantial impact on the results and therefore were excluded from the main model.

Feature annotation was performed using a multi-tiered approach. First, features were compared to an in-house library maintained by the Clinical Biomarkers Laboratory at Emory University. The in-house library was made up of over 300 authenticated reference standards run under the same chromatographic and ionization conditions used for the study samples. Features with a mass accuracy within 10 ppm and a retention-time agreement within 30 seconds were putatively annotated according to the in-house library annotation. Features that were not annotated using the in-house library underwent annotation using *xMSannotator*^21^ package. Annotations were prioritized as follows: HMDB annotations with confidence ≥ 2 followed by KEGG annotations with confidence ≥ 2 and finally Lipid Maps annotations with confidence ≥ 2. If a feature had multiple matches after the above prioritization, then the annotations with the highest confidence score were retained.

#### 2.4.2 Pathway Analysis

Metabolic pathway analysis was performed using four distinct approaches: (1) feature-wise gene set enrichment analysis (GSEA) and (2) permutation-based pathway analysis using the *Metapone*^22,23^ package; as well as (3) GSEA and (4) *Mummichog* pathway analysis techniques using *MetaboAnalyst*^24^. These approaches make use of unannotated feature lists from both HILIC and C18 and perform pathway analysis using a mixed-ionization mode. *Metapone* tests, however, utilize a fractional count approach to multiple annotation matches, where features with multiple matches are down weighted at (1/n)^0.5^. The number of matches were capped at 10 using the *max*.*match*.*count* parameter so that a feature matching an excessive number of annotations is not overly penalized. In contrast, *MetaboAnalyst* maps all possible matches to a metabolic network, assuming that the true metabolites will naturally cluster together within the same metabolic pathways. For *MetaboAnalyst*, mass tolerance was set to 5.0, rankings were based on the p-value, and primary ions were enforced. In both platforms, GSEA utilizes a rank-based approach where the permutation approaches from each package use overrepresentation analysis (ORA) and a strict p-value cut off of 0.05 to define features as associated or not associated. In order to highlight pathways associated across tests within a single platform, a Fisher-combined meta p value was calculated using the two sets of p values produced from each platform. For example, the *Metapone* feature-wise GSEA and *Metapone* permutation-based p values were used to calculate the *Metapone* meta p-value. Adjusted p values were calculated using Benjamini-Hochberg correction and local false discovery rates were calculated using *fdrtool*.

## 3 RESULTS

### 3.1 Study population

The study population consisted of 952 participants that provided a total of 1,546 plasma samples, drawn an average of 2.4 years after diagnosis for those with cognitive impairment (See **Supplemental Table S3** for a full breakdown). Among the participants with cognitive impairment, 80 were diagnosed with dementia (116 total samples) and 61 were classified as cognitively impaired, no dementia (CIND; 99 total samples) at follow-up (**Table 1**). Most dementia patients were diagnosed with probable or possible AD, followed by ischemic vascular dementia (**Supplemental Table S4**). In terms of demographic characteristics, those who developed cognitive impairment were on average older at enrollment (73 vs 69), more likely to be women (61% vs 58%), more likely to be born outside of the United States (53% vs 49%) and had less years of education (6.4 vs 8.4 years) than those who stayed cognitively healthy for the entire study period (**Table 1**). Diabetes was also more common among the cognitively impaired, though all participants had a relatively high rate with 42% of cognitively healthy participants and 59.6% of participants with cognitive impairment having a diabetes diagnosis either at the beginning of the study or receiving one throughout follow-up.

**Table 1:** Participant Demographic Information.

|  | **Cognitively Healthy** | **CI (All)** | **CIND** | **Dementia** |
|---|---|---|---|---|
| Number of Participants<br>(Total number of samples) | 811 (1,331) | 141 (251) | 61 (99) | 80 (116) |
| Baseline Age, mean (SD) | 69.0 (5.9) | 73.4 (6.9) | 72.5 (7.6) | 74.1 (6.3) |
| **Gender** |  |  |  |  |
| Men, n (%) | 338 (41.7%) | 54 (38.3%) | 25 (41.0%) | 29 (36.5%) |
| Women, n (%) | 473 (58.3%) | 87 (61.7%) | 36 (59.0%) | 51 (63.8%) |
| Education Years, mean (SD) | 8.3 (5.3) | 6.4 (5.6) | 7.0 (6.7) | 6.0 (4.6) |
| **Birthplace** |  |  |  |  |
| Mexico, n (%) | 345 (42.5%) | 62 (44.0%) | 27 (44.3%) | 35 (43.8%) |
| U.S.A., n (%) | 410 (50.6%) | 68 (48.2%) | 31 (50.8%) | 37 (46.3%) |
| Other, n (%) | 50 (6.2%) | 11 (7.8%) | 3 (4.9%) | 8 (10.0%) |
| **Diabetes Status** |  |  |  |  |
| No diabetes, n (%) | 467 (57.6%) | 57 (40.4%) | 25 (41.0%) | 32 (40.0%) |
| Diabetes, n (%) | 339 (41.8%) | 84 (59.6%) | 36 (59.0%) | 48 (60.0%) |

**Abbreviations:** CI = All forms of cognitive impairment; CIND = cognitive impairment, no dementia.
Note: A pooled repeated measures design was used, with some participants contributing multiple samples. Unless otherwise stated, demographic information is per participant not per sample. Values are represented as mean and standard deviation (SD) for continuous variables and number and precent for categorical variables.

### 3.2 Metabolites associated with cognitive impairment

Untargeted metabolomics was performed comparing plasma metabolite levels between the individuals who remained cognitively healthy throughout the study period and those who developed cognitive impairment. Based on a linear regression model, correcting for age and gender, a total of 45 metabolite features (33 C18 and 12 HILIC) were associated with cognitive status at an FDR<0.05 and 947 at p<0.05 (**Figure 1A**). The full MWAS summary statistics can be found in **Supplemental Table S5**. Annotations using the in-house library and xMSannotator can be found within **Supplemental Table S6**.

**Figure 1.**
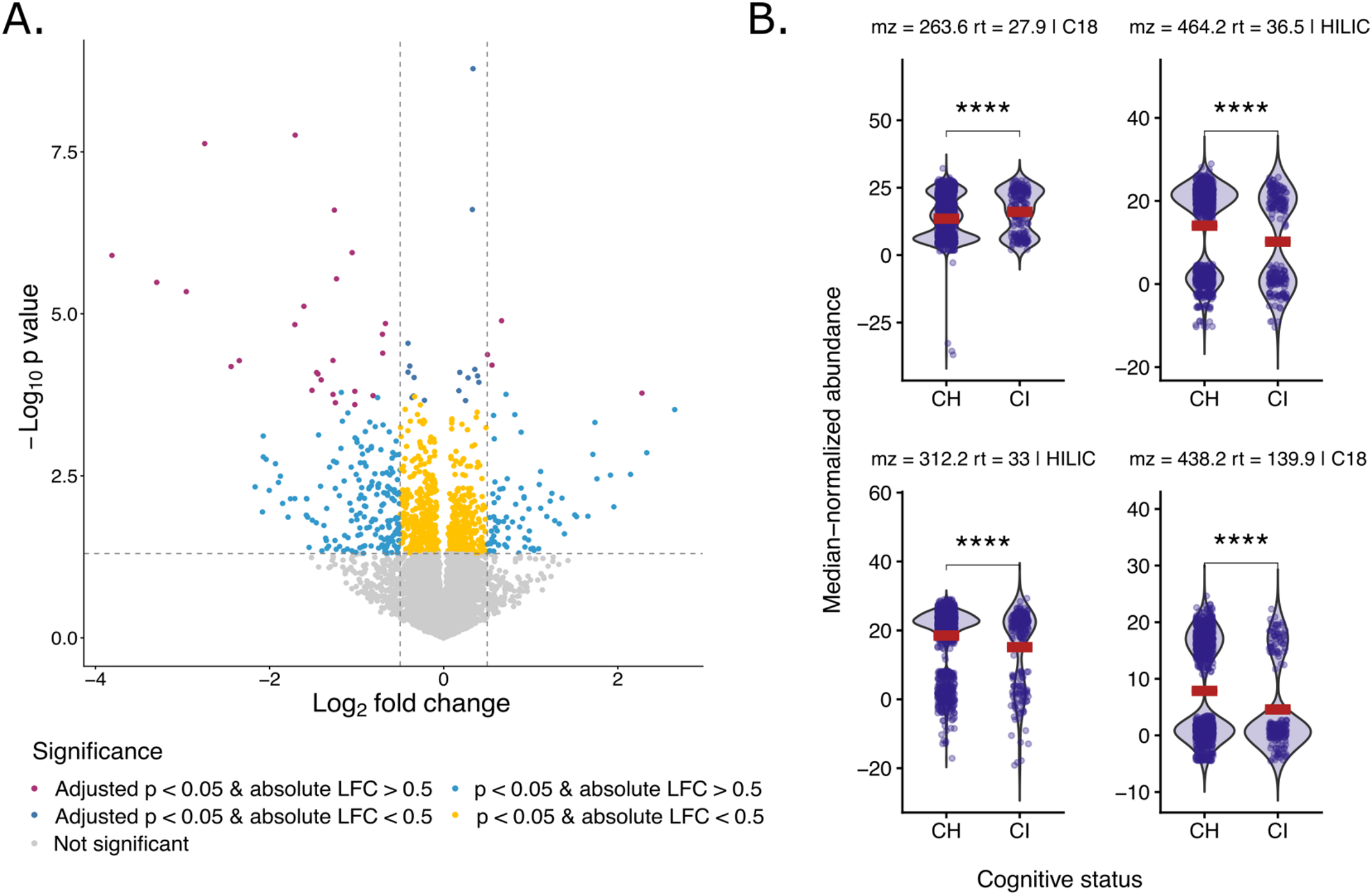
Metabolite wide association analysis (MWAS) results. MWAS was performed on untargeted LCMS metabolomics data. **A)** Volcano of MWAS results colored by significance level and log_2_ fold change thresholds. **B)** Violin plots of top six most significant features by p value colored by log fold change threshold as in A. mz = mass to charge ratio in, rt = retention time (in seconds). Both mz and rt values were rounded to one decimal place for easier display. Full values can be found within **Supplemental Table S5**. LFC = log_2_ fold change, CH = cognitively healthy, CI = cognitively impaired. **** indicates statistical significance.

The significant features with the LFC values are displayed in violin plots in **Figure 1B**. Ranking by statistical significance, the most significant feature (mz = 159.103, RT = 28.8; LFC = 0.34, 95% CI = 0.23, 0.44; FDR = 8.9 × 10^-6^) was increased in patients with cognitive impairment and putatively annotated to one of three hydroxyoctanoic acid isomers (2-, 3-, or 7-). These are 8-carbon straight-chain fatty acids containing a single hydroxyl that differ by the position of the -OH group along the carbon chain. 3-hydroxyoctanoic acid has previously been reported to be elevated in plasma of dementia patients^25^. Other top associations included additional features previously linked to dementia. For example, participants with cognitive impairment had higher levels of a feature putatively annotated to one of several C7 aldehydes and ketones (mz = 113.097, RT = 14.8; LFC = 0.33, 95% CI = 0.20, 0.45; FDR = 6.6 × 10^-4^), including heptanal which is a bioproduct of lipid peroxidation^26^. Decreased levels of a feature uniquely annotated to 3-oxohexacosanoic acid (mz = 409.369, RT = 280; LFC = -0.70, 95% CI = -1.03, -0.38; FDR= 0.012 1), a very long-chain keto fatty acid and metabolic byproduct of hexacosanoic acid, which is widely implicated in peroxisomal dysfunction and dementia, was also associated with cognitive decline. Finally, decreased levels of a feature putatively annotated as SM 30:1;O2 (mz = 647.511, RT = 33.7; LFC = -2.44, 95% CI = -3.638, -1.25; FDR=0.036) was also in alignment with previous studies showing altered levels of various sphingolipids including sphingomyelins associated with dementia^27^. Several associated features were also identified via match with the in-house library, including glucose (mz = 215.03, RT = 27.1; LFC = 0.09, 95% CI = 0.04, 0.14; FDR = 0.06), FA 22:5 (mz = 329.25, RT = 230.4; LFC = -0.17, 95% CI = -0.28, -0.05; FDR = 0.18), and an unidentified metabolite with accurate mass matching a deoxyhexose (mz = 199.038, RT = 28; LFC = -0.34, 95% CI = -0.51, -0.17; FDR = 0.026).

Sensitivity analyses to determine whether additional covariates modify the observed results, including education, birthplace, and metabolomic analysis batch in the model did not have a substantive impact on results (beta correlation r >0.95; **Supplemental Figure S2; Supplemental Table S7**). Additionally, the results did not change when using the same model with quantile normalization instead of median normalization (r=0.99; **Supplemental Figure S2**). Since sex is known to have an impact on both metabolism and dementia risk, in an independent analysis we compared the effect estimates of metabolites identified in the initial analysis (features filtered based on an un-adjusted p value < 0.05) in men and women separately (based on self-identified gender). LFC values were found to have a moderately strong correlation (r = 0.72, p < 2 × 10^-16^) between men and women (**Supplemental Figure S3, Supplemental Table S7**), highlighting general similarities across the findings.

Finally, since diabetes is both a key driver of metabolomic changes and a known risk factor for cognitive decline, we also examined the relationship between diabetes status, the metabolome, and cognitive impairment. Forty four percent of our cohort was diagnosed with diabetes, with almost sixty percent of participants with cognitive impairment having the diagnosis (**Table 1**). This increased prevalence of diabetes is in line with the known association between diabetes and dementia risk^2^. Furthermore, diabetes is known to impact similar metabolomic pathways to those observed in the present analysis^28^. Therefore, we next sought to determine whether the features that were associated with cognitive impairment were also associated with diabetes status. Based on a follow-up MWAS with diabetes status as the outcome variable, 353 (37%) of the 947 cognitive impairment associated features were also associated with diabetes status (using an MWAS p < 0.05 in both) (**Supplemental Table S8**). Furthermore, the feature LFC estimates across the MWAS for the two outcomes were moderately correlated (r = 0.51, p < 2.2 × 10^-16^; **Supplemental Figure S4**), suggesting that overall, the directionality across the individual feature associations was also quite similar. Still, adjusting for diabetes in the cognitive impairment regression had little impact on the results (r = 0.98, p < 2.2 × 10^-16^; **Supplemental Figure S4**; **Supplemental Table S7**).

### 3.2 Metabolic pathways associated with cognitive impairment

Next, to understand how broader metabolic pathways are altered in participants with cognitive impairment, pathway analysis was performed on the MWAS results using the four different methods across *Metapone* and *MetaboAnalyst*. Top pathways identified across tests can be found in **Figure 2** and **Table 2** with the full pathway analysis annotation results shown in **Supplemental Tables S10-S12**. Using *Metapone*, which tests a 372-pathway library, 44 metabolic pathways met the significant metabolite n threshold (>1) and were associated in the combined GSEA and ORA meta-analysis at an adjusted p<0.05. Across the individual methods, 45 pathways were associated in the feature-wise GSEA (57 at p<0.05) and 1 in the permutation-based ORA approach (23 at p<0.05). Using *MetaboAnalyst* with the Mummichog library (80 pathways total), none of the pathways reached significance at an adjusted meta p<0.05, however, 11 pathway associations were observed using the less stringent meta p<0.05 threshold. In the individual methods, the ORA approach had five pathways with p<0.05 and the GSEA approach had nine. Across the methods and libraries, the most consistently associated pathways involved fatty acids, including fatty acid metabolism, fatty acid activation, and de novo fatty acid biosynthesis. Similarly, membrane lipid pathways including glycosphingolipid biosynthesis – ganglioseries, glycosphingolipid biosynthesis – globoseries, glycerophospholipid metabolism, and sphingolipid metabolism were consistently linked across pathway analysis approaches. Finally, pathways involved in carbohydrate metabolism including sialic acid metabolism, galactose metabolism, and starch and sucrose metabolism were also consistently implicated. While not included in the Mummichog library, phenylalanine metabolism was identified as the most statistically significant pathway in the *Metapone* analyses, suggesting that this pathway may also play an important role in cognitive decline.

**Figure 2.**
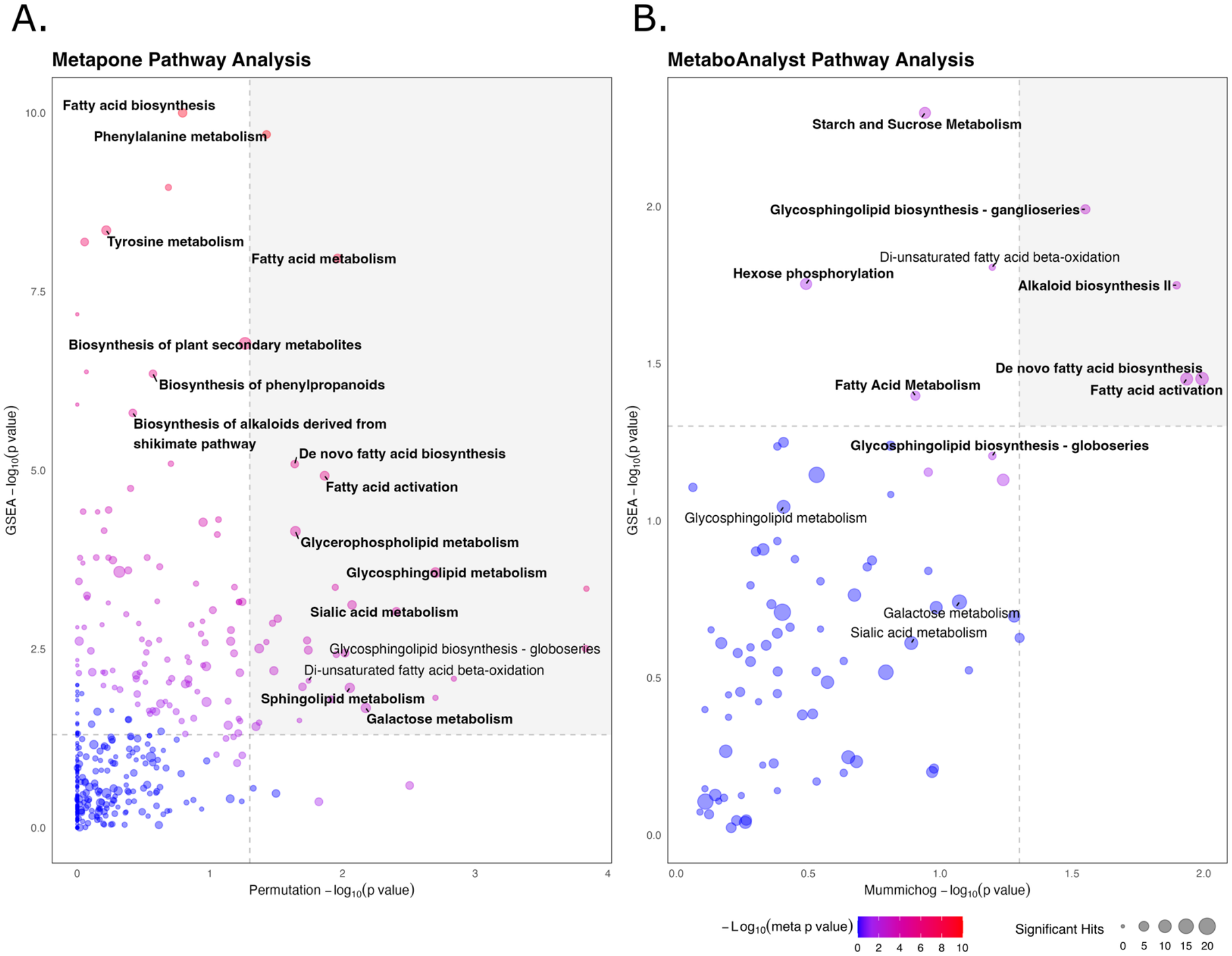
Metabolic pathways associated with cognitive decline. Pathway analysis was performed using four distinct approaches on two platforms. **A)** Shows results of feature-wise gene set enrichment analysis (GSEA) and permutation-based ORA pathway analysis using the *Metapone* R package and **B)** shows results of GSEA and ORA analyses using *MetaboAnalyst* with the Mummichog library and annotation approach. In both figures, the grey boxes highlight pathways with a p value < 0.05 in both tests. Pathway annotations are bolded if the pathway reaches significance in at least one test and has at least two significant metabolites. Dots are colored by the meta p value of the two tests run using that platform. The size represents the number of significant metabolites for each pathway. Summary statistics from top pathways can be found in **Table 2** and full pathway results and associated feature annotations can be found in **Supplemental Table S10** for *Metapone* and **Supplemental Table S11** and **S12** for *MetaboAnalyst*.

**Table 2:**
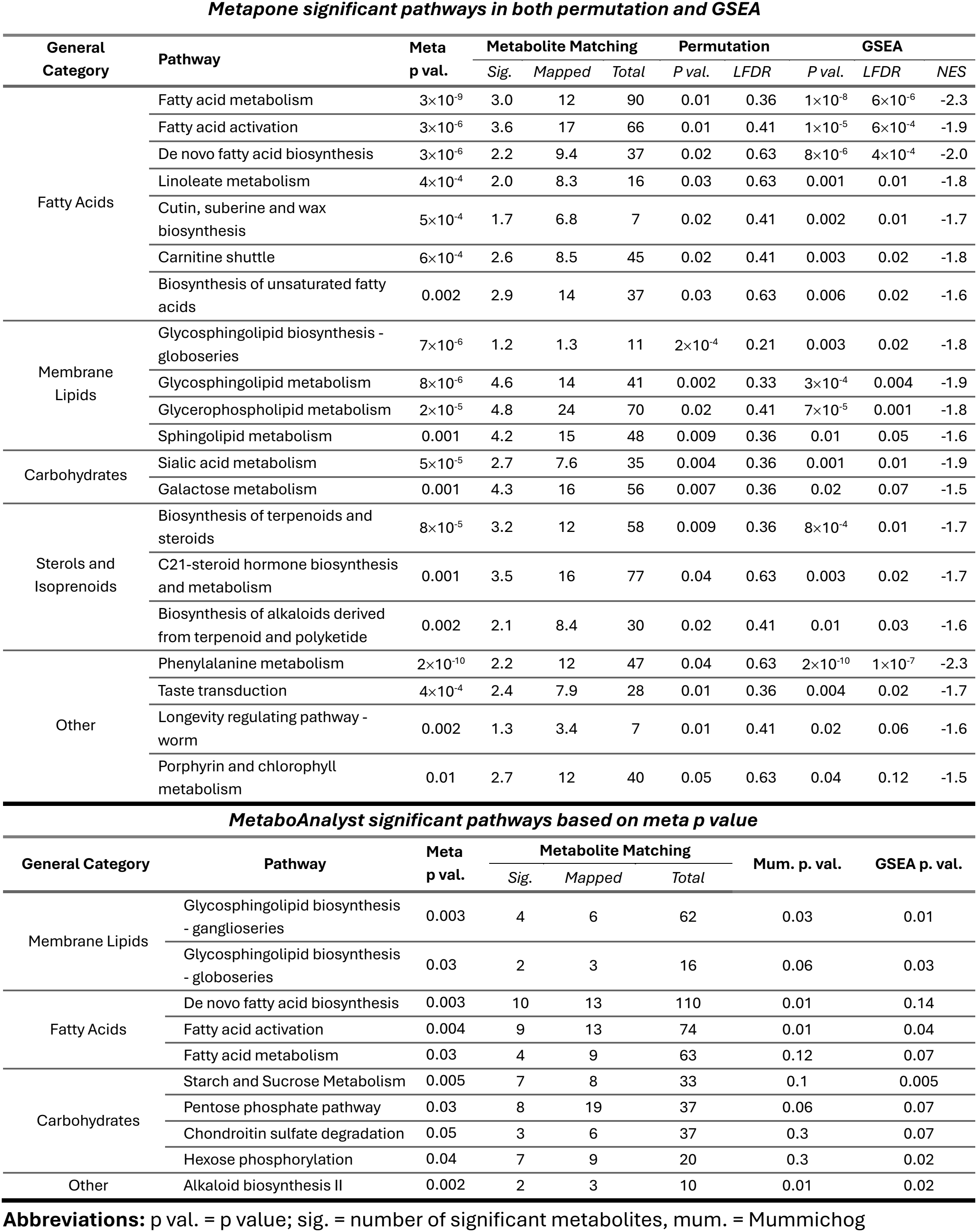
Top metabolic pathways associated with cognitive impairment.

| ***Metapone significant pathways in both permutation and GSEA*** |  |  |  |  |  |  |  |  |  |  |
| **General Category** | **Pathway** | **Meta p val.** | **Metabolite Matching** |  |  | **Permutation** |  | **GSEA** |  |  |
|  |  |  | *Sig.* | *Mapped* | *Total* | *P val.* | *LFDR* | *P val.* | *LFDR* | *NES* |
|---|---|---|---|---|---|---|---|---|---|---|
| Fatty Acids | Fatty acid metabolism | 3×10<sup>-9</sup> | 3.0 | 12 | 90 | 0.01 | 0.36 | 1×10<sup>-8</sup> | 6×10<sup>-6</sup> | -2.3 |
|  | Fatty acid activation | 3×10<sup>-6</sup> | 3.6 | 17 | 66 | 0.01 | 0.41 | 1×10<sup>-5</sup> | 6×10<sup>-4</sup> | -1.9 |
|  | De novo fatty acid biosynthesis | 3×10<sup>-6</sup> | 2.2 | 9.4 | 37 | 0.02 | 0.63 | 8×10<sup>-6</sup> | 4×10<sup>-4</sup> | -2.0 |
|  | Linoleate metabolism | 4×10<sup>-4</sup> | 2.0 | 8.3 | 16 | 0.03 | 0.63 | 0.001 | 0.01 | -1.8 |
|  | Cutin, suberine and wax biosynthesis | 5×10<sup>-4</sup> | 1.7 | 6.8 | 7 | 0.02 | 0.41 | 0.002 | 0.01 | -1.7 |
|  | Carnitine shuttle | 6×10<sup>-4</sup> | 2.6 | 8.5 | 45 | 0.02 | 0.41 | 0.003 | 0.02 | -1.8 |
|  | Biosynthesis of unsaturated fatty acids | 0.002 | 2.9 | 14 | 37 | 0.03 | 0.63 | 0.006 | 0.02 | -1.6 |
| Membrane Lipids | Glycosphingolipid biosynthesis - globoseries | 7×10<sup>-6</sup> | 1.2 | 1.3 | 11 | 2×10<sup>-4</sup> | 0.21 | 0.003 | 0.02 | -1.8 |
|  | Glycosphingolipid metabolism | 8×10<sup>-6</sup> | 4.6 | 14 | 41 | 0.002 | 0.33 | 3×10<sup>-4</sup> | 0.004 | -1.9 |
|  | Glycerophospholipid metabolism | 2×10<sup>-5</sup> | 4.8 | 24 | 70 | 0.02 | 0.41 | 7×10<sup>-5</sup> | 0.001 | -1.8 |
|  | Sphingolipid metabolism | 0.001 | 4.2 | 15 | 48 | 0.009 | 0.36 | 0.01 | 0.05 | -1.6 |
| Carbohydrates | Sialic acid metabolism | 5×10<sup>-5</sup> | 2.7 | 7.6 | 35 | 0.004 | 0.36 | 0.001 | 0.01 | -1.9 |
|  | Galactose metabolism | 0.001 | 4.3 | 16 | 56 | 0.007 | 0.36 | 0.02 | 0.07 | -1.5 |
| Sterols and Isoprenoids | Biosynthesis of terpenoids and steroids | 8×10<sup>-5</sup> | 3.2 | 12 | 58 | 0.009 | 0.36 | 8×10<sup>-4</sup> | 0.01 | -1.7 |
|  | C21-steroid hormone biosynthesis and metabolism | 0.001 | 3.5 | 16 | 77 | 0.04 | 0.63 | 0.003 | 0.02 | -1.7 |
|  | Biosynthesis of alkaloids derived from terpenoid and polyketide | 0.002 | 2.1 | 8.4 | 30 | 0.02 | 0.41 | 0.01 | 0.03 | -1.6 |
| Other | Phenylalanine metabolism | 2×10<sup>-10</sup> | 2.2 | 12 | 47 | 0.04 | 0.63 | 2×10<sup>-10</sup> | 1×10<sup>-7</sup> | -2.3 |
|  | Taste transduction | 4×10<sup>-4</sup> | 2.4 | 7.9 | 28 | 0.01 | 0.36 | 0.004 | 0.02 | -1.7 |
|  | Longevity regulating pathway - worm | 0.002 | 1.3 | 3.4 | 7 | 0.01 | 0.41 | 0.02 | 0.06 | -1.6 |
|  | Porphyrin and chlorophyll metabolism | 0.01 | 2.7 | 12 | 40 | 0.05 | 0.63 | 0.04 | 0.12 | -1.5 |
| ***MetaboAnalyst significant pathways based on meta p value*** |  |  |  |  |  |  |  |  |  |  |
| **General Category** | **Pathway** | **Meta p val.** | **Metabolite Matching** |  |  | **Mum. p. val.** | **GSEA p. val.** |  |  |  |
|  |  |  | *Sig.* | *Mapped* | *Total* |  |  |  |  |  |
| Membrane Lipids | Glycosphingolipid biosynthesis - ganglioseries | 0.003 | 4 | 6 | 62 | 0.03 | 0.01 |  |  |  |
|  | Glycosphingolipid biosynthesis - globoseries | 0.03 | 2 | 3 | 16 | 0.06 | 0.03 |  |  |  |
| Fatty Acids | De novo fatty acid biosynthesis | 0.003 | 10 | 13 | 110 | 0.01 | 0.14 |  |  |  |
|  | Fatty acid activation | 0.004 | 9 | 13 | 74 | 0.01 | 0.04 |  |  |  |
|  | Fatty acid metabolism | 0.03 | 4 | 9 | 63 | 0.12 | 0.07 |  |  |  |
| Carbohydrates | Starch and Sucrose Metabolism | 0.005 | 7 | 8 | 33 | 0.1 | 0.005 |  |  |  |
|  | Pentose phosphate pathway | 0.03 | 8 | 19 | 37 | 0.06 | 0.07 |  |  |  |
|  | Chondroitin sulfate degradation | 0.05 | 3 | 6 | 37 | 0.3 | 0.07 |  |  |  |
|  | Hexose phosphorylation | 0.04 | 7 | 9 | 20 | 0.3 | 0.02 |  |  |  |
| Other | Alkaloid biosynthesis II | 0.002 | 2 | 3 | 10 | 0.01 | 0.02 |  |  |  |

**Abbreviations:** p val. = p value; sig. = number of significant metabolites, mum. = Mummichog

## 4 DISCUSSION

Metabolomic changes associated with cognitive decline provide important insight into potential markers or drivers of dementia and cognitive impairment. In the present study, we identified both individual metabolites as well as metabolic pathways that were associated with cognitive decline in a community-based study of Mexican Americans. Using untargeted LC-HRMS, we identified 45 features associated with cognitive impairment after stringent multiple-testing correction. Furthermore, pathways involving fatty acids, membrane lipids, carbohydrate metabolism, and phenylalanine were enriched in the metabolome of those who experienced cognitive decline, validating and building upon previous findings in Non-Hispanic White populations.

The participants of the SALSA represent a uniquely at-risk and understudied demographic in dementia research. This cohort is comprised entirely of Mexican Americans, half of whom were born in Mexico and half in the United States. This population has a known higher risk of dementia^6^, but are nevertheless underrepresented in dementia metabolomics research. Furthermore, the participants in this analysis also had low education levels and high rates of diabetes, two known risk factors for dementia and cognitive decline^1,2,29^. The known impact of diabetes on both cognitive impairment and the metabolome suggests a potential role as a confounder in this study. Indeed 37% of all features that were identified as associated with cognitive impairment were also associated with diabetes, highlighting an important overlap in metabolomic changes in these conditions. However, a sensitivity analysis comparing the MWAS results with and without including diabetes as a covariate showed very similar changes, suggesting that diabetes status is not confounding the association between the metabolomic changes and cognitive decline. Instead, we suspect that these two diseases share similar underlying metabolic drivers leading to high rates of co-occurrence.

Several metabolites have been previously associated with cognitive impairment among Latino/Hispanic populations, including altered sugars (such as glucose, mannose, ribitol, and mannitol/sorbitol),^30-32^ lipids (such as 1-arachidonoyl-GPE (20:4n6), glycolithocholate sulfate, and 1-palmitoleoyl-GPC (16:1))^33^ and fatty acid metabolism^34^. Our results also highlight changes in carbohydrate metabolism, membrane lipids, and fatty acid metabolism. Our MWAS showed a trend towards increased glucose which has been widely linked to increased dementia risk, even in people without diabetes^35^. Glucose is the brain’s primary energy source, and impaired glucose metabolism is a well-established feature of AD^36^. Changes in pathways related to carbohydrate metabolism may therefore reflect altered energy metabolism with potential consequences both centrally and peripherally. Furthermore, enrichment in sialic acid metabolism, also a carbohydrate, has potential disease-relevant implications, including impacts on immune activation and associations with obesity, insulin resistance, and diabetes^37,38^. While sialic acid is found throughout the body, it is most highly concentrated in the brain where it is known to play an important role in key neuronal processes and is disrupted in AD^37^. However, since sialic acid is primarily produced in the brain rather than crossing the blood brain barrier from the periphery, it is unclear how accurately changes in sialic acid metabolism in the blood reflect changes in the brain.

The most consistently altered metabolic pathways in our analysis were pathways involving fatty acid metabolism. In addition to the pathway results, we reported changes in several putatively annotated features involved in fatty acid metabolism including hydroxyoctanoic acid, 3-oxohexacosanic acid, and FA 22:5. These results are in alignment with previous studies showing changes in fatty acid metabolism in both a Puerto Rican cohort^34^ as well as in several studies conducted in Non-Hispanic Whites^3-5^. Fatty acids play important roles in energy storage, cell membrane composition, and cell signaling throughout the body and have been linked to cardiovascular and metabolic health as well as inflammation^39^. In addition to more general fatty acid pathways, linoleate metabolism was identified as a specific subtype of fatty acid metabolism that was associated with cognitive decline. Altered levels of linoleic acid has been previously associated with dementia, with lower levels of linoleic acid in plasma being associated with dementia risk^5^ and higher levels of linolic acid observed within the brains of AD patients^40^. Linoleic acid is an essential dietary derived nutrient, that is thought to modulate inflammation, oxidative stress, and cardiovascular health, all key modifiers of dementia risk^41^.

Changes in membrane lipids were another common theme in our pathway analysis results. In alignment with a previous study showing changes in 1-arachidonoyl-GPE (20:4n6) and 1-palmitoleoyl-GPC (16:1) in Latino Americans^33^, our study highlights changes in metabolic pathways involved in membrane lipids including glycerophospholipid metabolism. Changes in membrane lipids are widely found to be associated with dementia and cognitive decline across metabolomic studies of different populations^3-5^. Sphingolipids and glycosphingolipids (a type of sphingolipid) have been linked mechanistically and epidemiologically to a wide range of neurological diseases including Parkinson’s disease, multiple sclerosis, and AD^27^. The present study replicates this association showing specific enriched pathways, including glycosphingolipid biosynthesis – globoseries, glycosphingolipid biosynthesis – ganglioseries, glycosphingolipid metabolism, and sphingolipid metabolism, all statistically significantly associated with cognitive impairment. Sphingomyelin, a type of sphingolipid and important component of the neuronal myelin sheath, was also found to be altered in our MWAS with a decrease in the putatively annotated sphingomyelin SM30:1;O2 associated with cognitive impairment, perhaps reflecting a decrease in neuronal integrity and signaling capacity. However, whether circulating levels of glycerophospholipids and sphingolipids represent changes occurring in the brain remains poorly understood. Systemic effects of these membrane lipids, however, are also wide reaching, modulating numerous cellular processes including cell growth, cell adhesion, inflammation, apoptosis, and cellular senescence, all of which can modify brain health^42^.

Overall, phenylalanine metabolism was the most statistically significant pathway we identified. This result was largely driven by a highly statistically significant result in the *Metapone* feature-wise GSEA analysis that was also confirmed in the *Metapone* permutation-based ORA. This finding is also in line with previous research showing lower plasma phenylalanine levels in participants who later went on to develop cognitive impairment as well as those with mild cognitive impairment (MCI) and AD^43,44^. Unlike membrane lipids, phenylalanine does cross the blood brain barrier and has the potential to influence cognitive performance and brain health through both central and peripheral actions. Possible mechanisms by which changes in phenylalanine metabolism could impact cognition include direct competition with other large neutral amino acids (such as tryptophan) to cross the blood brain barrier, altered brain protein synthesis, and disrupted myelin turnover^44^.

While this study provides insights into metabolic changes associated with cognitive decline in Mexican Americans and corroborates previous findings, there are some important limitations. Although the present study is unique in capturing an underrepresented demographic in metabolomics research, the original SALSA study was not designed with metabolomics in mind. We were able to make use of the samples that were available, however, this was not always the baseline sample and the sample size was limited to 952 individuals, including 141 participants with cognitive impairment, from among the 1789 SALSA participants enrolled in the cohort. While the metabolomic samples were selected based on availability, the demographic features of participants with and without metabolomic data are very similar, suggesting that there are not clear signs of selection bias. With the limited sample size of cases, we were unable to distinguish in these analyses between patients with CIND and those with dementia, or between dementia subtypes. Furthermore, while the original SALSA study included repeated samples for participants, both before and after onset of cognitive impairment, we were not able to achieve that level of granularity with the subset of samples remaining for metabolomics. Instead, our study should be considered a pooled repeated measures analysis as some participants have multiple samples included, but most patients do not. Additional studies are needed for the identification of both early predictors of cognitive decline and markers of progression.

In addition, we also faced challenges that are associated with all untargeted metabolomics studies. While untargeted metabolomics provides the opportunity to use a hypothesis-free approach to identify potentially novel metabolic changes, feature annotation remains a major limiting factor in all untargeted MWAS studies. Although we utilized best practices in feature annotation including an in-house library with internally validated annotations and the gold standard of annotation packages, most features could not be confidently annotated, limiting interpretation of the MWAS results. Even successfully annotated features ideally need to be further validated using the proper standards. We designed a robust pathway analysis pipeline, utilizing multiple analysis approaches and packages to overcome these limitations. However, even with this multi-pronged approach, several seemingly implausible, non-human pathways, were identified as statistically significant at marginal levels (p<0.05). These pathways were driven by either a) endogenous human metabolites matching non-specifically to a metabolic pathway or b) exogenous metabolites representing either dietary differences or inaccurate annotations. This highlights the importance of considering both the pathway name, but also the putative features that are driving each of the results when interpreting pathway analysis results.

Together the present study identified important metabolomic changes within this high risk, low socioeconomic status, Mexican American community-based study that are associated with cognitive decline. We highlight metabolic changes related to fatty acids, membrane lipids, carbohydrates, and phenylalanine as associated with cognitive impairment, building upon previous studies in Non-Hispanic Whites and highlighting the importance of these metabolic pathways for cognitive impairment specifically within Mexican Americans. Studies evaluating the mechanism by which these metabolic pathways may shape in brain health could provide novel avenues for diagnostic and therapeutic targeting.

## Data Availability

The raw metabolomics data is publicly available on Metabolomics Workbench (doi: 10.21228/M87G31), processed data is included with the manuscript.

https://www.metabolomicsworkbench.org/data/DRCCMetadata.php?Mode=Project&ProjectID=PR003361

## ACKNOWLEDGMENTS

The authors thank the staff members and participants in the SALSA Study.

This project was supported by the National Institute of Neurological Disorders and Stroke, National Institute on Aging (grant number: AG012975, AG033751), and National Institute of Diabetes and Digestive and Kidney Diseases (grant number: DK060753).

## CONSENT STATEMENT

All participants performed written informed consent at the time of study enrollment and SALSA was approved annually by the institutional review boards of the University of California at San Francisco (UCSF) and Los Angeles (UCLA), University of Michigan, and Columbia University

## DATA AVAILABILITY STATEMENT

The metabolomics data is publicly available on Metabolomics Workbench (doi: 10.21228/M87G31). The SALSA dataset is publicly available at https://www.icpsr.umich.edu/web/NACDA/studies/22760. All analysis code will be made publicly available on GitHub at the time of publication.

