## Supplemental Figures for "Untargeted plasma metabolomic profiling of cognitive impairment in an elderly Latino community-based cohort"

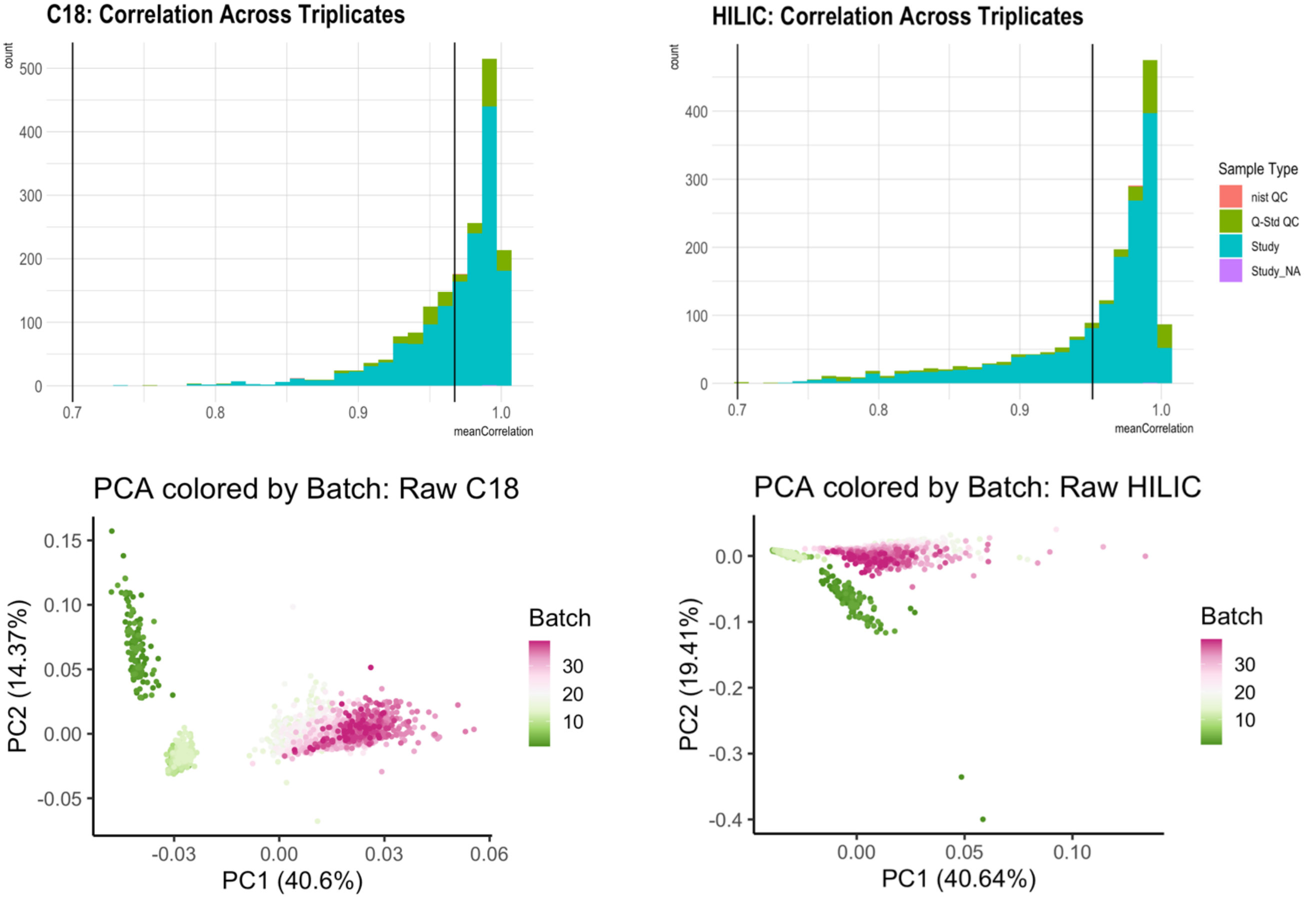


**Figure S1. Quality Control. A)** Results show mean correlation across triplicates in the raw, unprocessed data for both standards and samples. Note that no sample had a correlation that fell below the 0.7 pre-determined quality control threshold. **B)** PCA clustering of unprocessed samples colored by batch show clear batch effects.

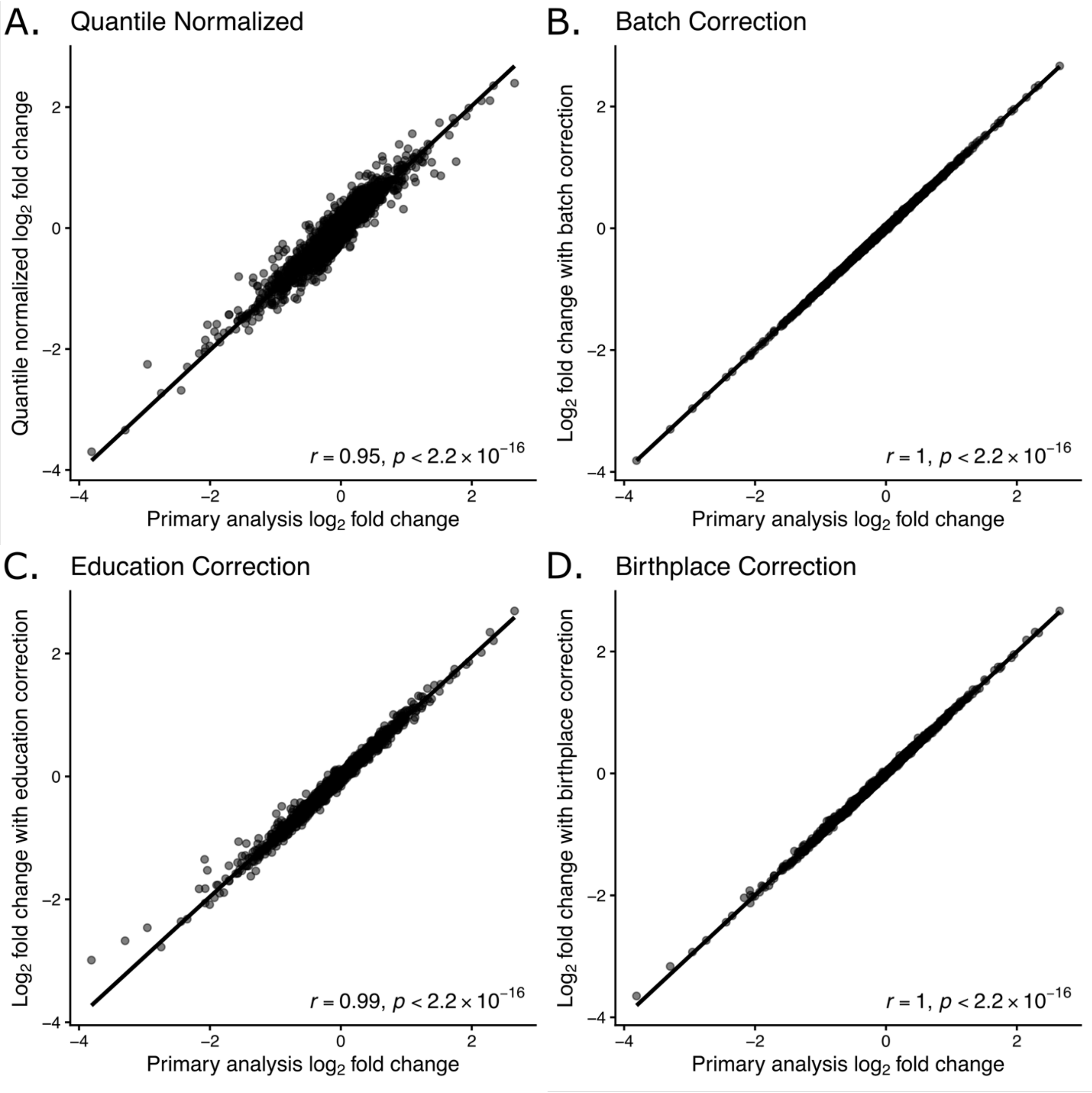



**Figure S2. Sensitivity analyses.** Sensitivity analyses were performed comparing the results of the primary MWAS analysis (**Figure 1**; **Supplemental Table 4**) to various other regression models. Scatter plots show correlation between $\log_2$ fold change values in the primary analysis and the sensitivity analysis. **A)** Regression results using identical covariates as the primary analysis, but quantile normalization instead of median normalization. **B)** In addition to batch correction using Combat, a regression analysis was run including batch as a covariate in the regression model. Regressions were also run adding **C)** education and **D)** birthplace as additional covariates. r = Pearson correlation coefficient p = p value. Data represents 10,391 features from a total of 1,546 plasma samples. Full summary statistics can be found in **Supplemental Table S7**.

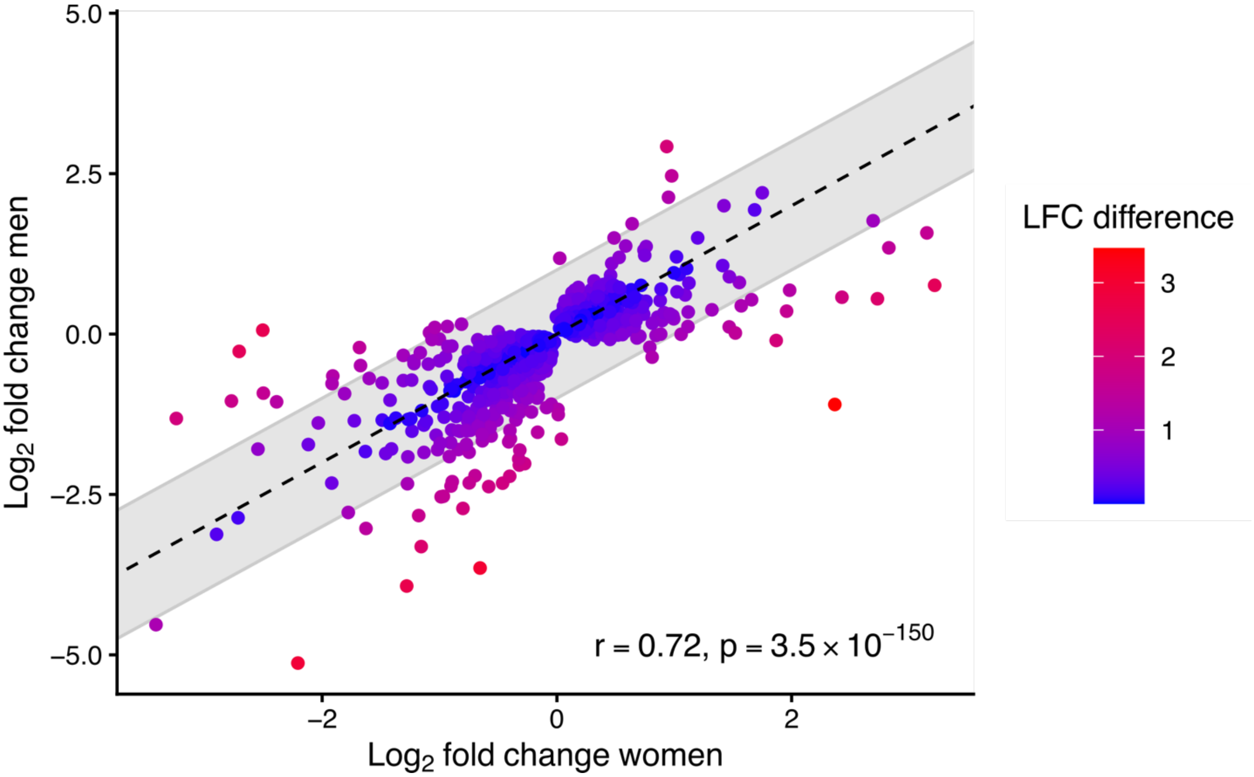


**Figure S3. Comparison of metabolomic profiles associated with cognitive impairment in men and women.** Features found to be associated with cognitive impairment in the primary MWAS (**Figure 1**; **Supplemental Table 4**) at $p < 0.05$ (944 total features) were used in a secondary regression model in just men or just women. The correlation of the $\log_2$ fold change (LFC) values is shown in a scatter plot. Each dot is colored by the absolute value of the LFC difference (LFC men – LFC women) with dots falling outside of the grey section having more than an absolute LFC difference of 1. Full summary statistics can be found in **Supplemental Table S8**.

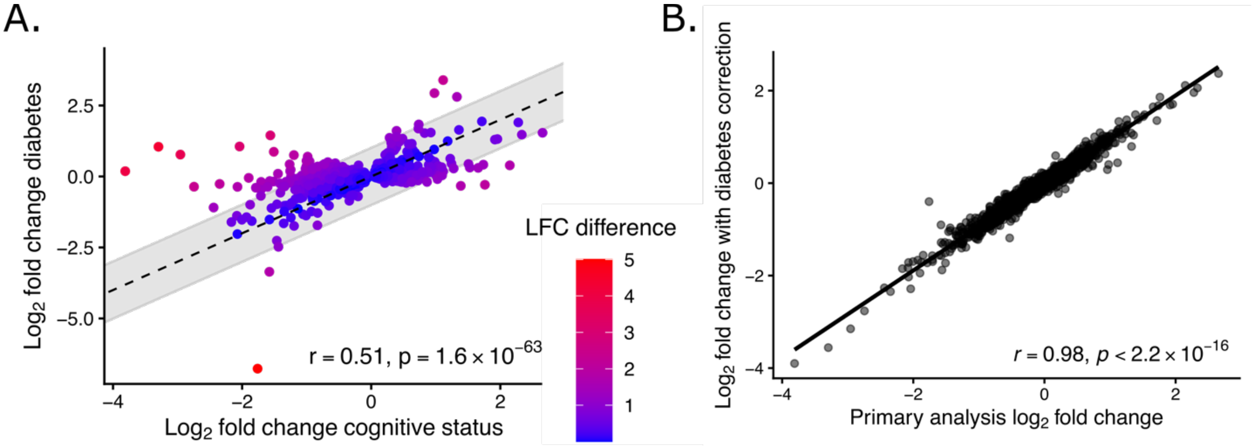


**Figure S4. Metabolic changes associated with cognitive decline overlap with diabetes but are not driven by it. A)** A linear regression was performed to determine whether the MWAS features associated with cognitive decline (at $p < 0.05$; **Figure 1**; **Supplemental Table S5**) are also associated with diabetes status (944 total features). Scatter plot shows correlation between the $log_2$ fold change (LFC) values in the diabetes analysis compared to the primary cognitive analysis. Dots are colored by the absolute value of the LFC difference (LFC cognitive status – LFC diabetes). Features that fall outside of the grey region have an absolute LFC difference greater than 1. Full summary statistics can be found in **Supplemental Table S9. B)** A sensitivity analysis was run adding diabetes status as a covariate to the primary MWAS analysis. The scatter plot shows the correlation in LFC values between the primary analysis and the analysis with diabetes added as a covariate. Data represents 10,391 features from a total of 1,546 plasma samples. Full summary statistics can be found in **Supplemental Table S7**.
